# P-KIDs CARE at the First Site of Care: Clinical and Implementation Outcomes from a Two-Site Pilot in Northern Tanzania

**DOI:** 10.64898/2026.12.03.26369606

**Authors:** Elizabeth M. Keating, Anord Anthony, Rosalia Njau, Francis Sakita, Joaquim Magoma, Deusdedith Marandu, Emmanuel Minja, Itikija Msuya, Getrude Nkini, Nancy Mmary, Irene Mushi, Teresia Mushi, Esther Kiwelu, Suzan Kitomari, Joao Ricardo Nickenig Vissoci, Heather T. Keenan, Jennie L. Hill, Melissa H. Watt, Catherine A. Staton, Blandina T. Mmbaga

## Abstract

**Background:** In Northern Tanzania, pediatric injury patients experience significant delays from first care to definitive care. Using an implementation science approach, we developed an intervention to address barriers to care and referral at the first site of care: Prevention of Kilimanjaro Injury and Disability through Children’s Access to Rapid Evaluation (P-KIDs CARE). P-KIDs CARE consists of four bundled components: a pediatric injury training course, pediatric injury guidelines, a referral decision support tool, and a family caregiver counseling template. Our aim was to pilot the P-KIDs CARE intervention at two first sites of care and report clinical and implementation outcomes from Proctor’s Implementation Outcomes Framework.

**Methods:** This sequential cohort pilot trial was conducted at two first sites of care, Hai District Hospital and Pasua Health Centre. During the pre-intervention phase (August 2024-August 2025) and the post intervention phase (March 2026-November 2026), pediatric injury patients were prospectively enrolled in a pediatric injury registry. Time to care was defined as time of arrival at the first site of care through time of arrival to definitive care, which is the last facility that a patient visited that had the resources to care for them. Pearson’s chi squared was used to compare time to care before and after P-KIDs CARE implementation. During the post intervention pilot of P-KIDs CARE, healthcare providers were encouraged to use the intervention to assist them in their care and disposition decision-making for pediatric injury patients. After any referral, the healthcare providers were invited to complete a survey and in-depth interview to solicit feedback on P-KIDs CARE. In addition, family caregivers of pediatric injury patients were invited to participate in an in-depth interview to solicit feedback on the intervention. The survey included the four-item acceptability of intervention measurement (AIM), four-item intervention appropriateness measurement (IAM), and four-item feasibility of intervention measurement (FIM) tools. Mean AIM, IAM, and FIM scores were generated by assigning scores of 1-5 for each response (1=strongly disagree, 2= disagree, 3= neutral, 4=agree, 5=strongly agree), and dividing by four. Qualitative interviews were thematically coded for acceptability, appropriateness, and feasibility, as well as suggested improvements to P-KIDs CARE.

**Results:** In the pre-intervention phase from August 2024-August 2025, a total of 454 pediatric injury patients were seen at the two health facilities and 34 patients were referred. In the post-intervention phase from March-November 2026, a total of 189 patients were seen and 36 were referred. The time from arrival at first health facility to definitive care decreased from a mean of 63.10 ± 141.45 hours pre-intervention to 14.35 ± 21.95 hours post-intervention (p=0.011). The missed referral rate was higher in the pre-intervention group than the post-intervention group (64.9% vs 20.0%, p<0.001). In the post-intervention pilot, 34 healthcare providers filled out the survey, and 61 qualitative participants were enrolled in in-depth interviews, including 27 healthcare providers and 27 family caregivers. The mean AIM score was 4.66 (sd=0.34) out of a maximum possible score of 5. The mean IAM score was 4.64 (sd=0.35). The mean FIM score was 4.69 (sd=0.36). P-KIDs CARE was found to be qualitatively acceptable, appropriate, and feasible to healthcare providers, and satisfactory to family caregivers. Both groups suggested improvements to the intervention.

**Conclusion:** In pilot testing, the P-KIDs CARE intervention decreased time to care and the missed referral rate at two first sites of care in Northern Tanzania. It was found to be highly acceptable, appropriate, and feasible to healthcare providers, as well as satisfactory to family caregivers of pediatric injury patients. Our use of a robust co-design approach to develop P-KIDs CARE likely contributed to our favorable outcomes. These results support undertaking a full trial to scale P-KIDs CARE and determine the clinical effectiveness, implementation, and economic value at larger scale.

## Introduction

Childhood injury mortality is concentrated in low- and middle-income countries (LMICs), which account for more than 95% of pediatric injury deaths.^1^ Children in Sub-Saharan Africa (SSA) are even more disproportionately affected, as SSA has the highest regional rate of unintentional injury death. In 2021, unintentional injury mortality among children 0-19 years ranged from 14.6 to 22.7 deaths per 100,000 across SSA, compared with 1.5 to 3.9 per 100,000 in selected high-income regions.^2^ We know that rapid access to care leads to optimal outcomes; over a third of injury deaths could be prevented by access to high-quality, rapid trauma care.^3,4^

In Northern Tanzania, pediatric injury patients experience significant delays from first care at primary health facilities to definitive care.^5^ Our previous work has demonstrated barriers at the first site of care that lead to delays in care of these pediatric injury patients, such as absence of training in pediatric injury care, delays in disposition decision-making, and non-standardized referral pathways.^6,7^ Thus, we identified a need for an intervention at the first site of care to improve care and referral processes. Interventions such as this exist in high-income settings,^8^ but not in LMICs.

Using an implementation science approach, we developed an intervention to address local barriers to care and referral at the first site of care: Prevention of Kilimanjaro Injury and Disability through Children’s Access to Rapid Evaluation (P-KIDs CARE). P-KIDs CARE intervention was co-designed to improve care of and decrease time from first care to definitive care for pediatric injury patients in Northern Tanzania. P-KIDs CARE consists of four bundled components: a pediatric injury training course, pediatric injury guidelines, a referral decision support tool, and a family caregiver counseling template.

Our aim was to pilot the P-KIDs CARE intervention at two first sites of care and report clinical and implementation outcomes from Proctor’s Implementation Outcomes Framework.^9^ We aimed to see if the intervention would decrease time from first care to definitive care and decrease the missed referral rate in the post-intervention pilot. We measured implementation outcomes such as acceptability, appropriateness, feasibility, and satisfaction of the P-KIDs CARE intervention from the perspective of healthcare providers and family caregivers of pediatric injury patients.

This assessment of outcomes will provide preliminary data for a fully powered clinical trial to determine the clinical effectiveness of P-KIDs CARE in decreasing time to definitive care and patient outcomes including morbidity and mortality.

## Methods

### Study Design

This was a sequential cohort pilot feasibility trial that used three data sources: quantitative registry data, quantitative surveys for healthcare providers, and qualitative interviews of healthcare providers and family caregivers of pediatric injury patients. The P-KIDs CARE intervention development process was described in a prior publication that is currently under review. During the pre-intervention phase (August 2024-August 2025) and the post intervention phase (March-November 2026), pediatric injury patients were prospectively enrolled in a pediatric injury registry at two first sites of care in Northern Tanzania. We used this registry to measure time from first care to definitive care, and measure outcomes for these patients.

Definitive care was defined as the last facility the patient went for care that had the resources to care for them. During the post-intervention pilot phase, healthcare providers were encouraged to use the intervention to assist them in their care and disposition decision-making for pediatric injury patients. After any referral, quantitative surveys of healthcare providers were completed for each patient that was referred to a higher level of care in order to measure acceptability, appropriateness, and feasibility. Also in the post-intervention phase, we performed qualitative interviews with healthcare providers to further explore acceptability, appropriateness, feasibility, and any suggested changes to the intervention. We also performed qualitative interviews with family caregivers to determine satisfaction with the intervention and any suggested changes.

**Table.** Outcomes in our Study informed by Proctor’s Implementation Outcomes Framework^9^.

| **Outcome** | **Definition** | **Data type** | **When it is being measured relevant to intervention** | **How it is being measured** |
|---|---|---|---|---|
| **Service Outcomes** |  |  |  |  |
| Effectiveness | Missed referral rate | Quantitative | Pre and post | Pediatric injury registry |
| Timeliness | Time from first care to definitive care | Quantitative | Pre and post | Pediatric injury registry |
| **Implementation Outcomes** |  |  |  |  |
| Acceptability | Acceptability of the intervention to healthcare providers | Quantitative | Post | Acceptability of intervention measurement (AIM) |
|  |  | Qualitative | Post | Interviews with healthcare providers |
| Appropriateness | Appropriateness of the intervention to healthcare providers | Quantitative | Post | Intervention appropriateness measurement (IAM) |
|  |  | Qualitative | Post | Interviews with healthcare providers |
| Feasibility | Feasibility of the intervention to healthcare providers | Quantitative | Post | Feasibility of intervention measurement (FIM) |
|  |  | Qualitative | Post | Interviews with healthcare providers |
| **Client Outcome** |  |  |  |  |
| Satisfaction | Family caregiver satisfaction with the intervention | Qualitative | Post | Interviews with family caregivers |

### Study Setting

This study was conducted at three health facilities that are a part of the Kilimanjaro Christian Medical Centre trauma referral system in Northern Tanzania. Two first sites of care, or primary health facilities, were included: Hai District Hospital and Pasua Health Centre. Hai District Hospital is a government district-level hospital in Hai, Tanzania. Pasua Health Centre is a government health center in urban Moshi, Tanzania. They vary in their size, level of available care, and distance from KCMC, which will improve the generalizability of our findings. They both have an Outpatient Department (OPD) where pediatric injury patients are seen, and a Paediatric Ward for admission of cases. There are basic medications, laboratory examinations, an X-ray and ultrasound, though no radiologist to interpret images. High District Hospital has an orthopedic surgeon. Most care is provided by medical officers, who are medical doctors with basic training. We also included KCMC which is a tertiary zonal referral hospital in Northern Tanzania. KCMC serves approximately 12 million people and is a referral site for injured children that require specialized investigations, surgery, imaging, and treatment. Both pediatric and surgical subspecialists are available including pediatric surgeons, orthopedic surgeons, neurosurgeons, ophthalmologists, burn surgeons, and a specialized burn center.

### Ethical Approval

This study received ethical approval from the institutional review boards at the Tanzania National Institute for Medical Research (NIMR/HQ/R.8a/Vol.IX/4630; approved 5/21/2024), KCMC (Research Proposal No. 1450; approved 1/22/2024), and the University of Utah (IRB_00169039; approved 7/27/2023).

### Quantitative Data Collection

#### Pediatric Injury Registry

The KCMC pediatric injury registry was created in November 2020 and expanded to include Pasua Health Centre and Hai District Hospital in August 2024.^10^ Registry enrollment details can be found in other publications; briefly, patients were enrolled in the registry on presentation to the health facility if they were less than 18 years old and had an injury sustained in the past six months. Injury types included burns, fractures, lacerations, traumatic brain injuries, ingestion slash poisonings, animal envenomation, road traffic injuries, falls, drownings, penetrating trauma, non-accidental trauma, and sexual abuse or rape. If a patient initially enrolled in the registry at Hai District Hospital or Pasua Health Centre was then referred to KCMC, their data collection continued on the same patient ID at both facilities and they were followed prospectively through the health system.

The registry is prospective and data entry is recorded on tablets in REDCap.^11^ The outcomes extracted for this analysis included time to care and referral status. Time to care was defined as time of arrival at first site of care through time of arrival to definitive care, which is the last facility that a patient visited that was able to care for them. In addition, we accessed the registry and applied the referral decision support tool of the P-KIDs CARE intervention retrospectively to the data to determine a missed referral rate and a suboptimal referral rate.

#### Surveys

During the post intervention pilot of P-KIDs CARE, healthcare providers were encouraged to use the intervention to assist them in their care and disposition decision-making for pediatric injury patients. After any referral, the healthcare providers were invited to complete a quantitative survey to assess acceptability, appropriateness, and feasibility of P-KIDs CARE. The survey included the four-item acceptability of intervention measurement (AIM), four-item intervention appropriateness measurement (IAM), and four-item feasibility of intervention measurement (FIM) tools. The survey was administered by a research assistant and was performed in English due to a lack of validation in Swahili. They survey was filled out via a physical copy and then input into an Excel spreadsheet by the research assistant.

### Qualitative Data Collection

#### Interviews with Healthcare Providers

After any referral, healthcare providers were also invited to participate in an in-depth interview. Semi-structured IDIs were completed with 27 healthcare providers who referred a pediatric injury patient from Pasua Health Centre or Hai District Hospital to a higher level of care.

Healthcare providers were eligible to participate in an IDI if they saw a pediatric injury patient in the outpatient department or the pediatric ward and referred them to a higher level of care In addition, they were fluent in Swahili or English and able to provide informed consent.

Participants were provided a copy of the consent form by the research assistants, and this was read aloud. Participants then provided their written informed consent prior to completing the interview. Participants received 20,000 Tanzanian shillings (approximately 8 U.S. dollars) for their time and transport. The number of IDIs was preset to 24-30 and informed by team based discussions of when thematic saturation was likely to occur.^12^

The IDI guide was developed to determine healthcare providers’ view on acceptability, appropriateness, feasibility, and any suggested changes to the intervention. The guide was translated from English to Swahili by three members of our research team that are native speakers, underwent vigorous check for accuracy in translation meetings by a robust team of Swahili speakers, and pilot tested by our team for comprehension and question flow. IDIs were conducted between March 2026 and November 2026. All IDIs were conducted in Swahili by three trained Tanzanian team members with extensive experience and training in qualitative interviewing. All interviewers completed two weeks of vigorous training, including qualitative interviewing strategies and familiarity with the study protocol and qualitative interview guides. IDI were conducted in quiet private locations within the health facilities. Each IDI took approximately 1 hour. Interviews were audio recorded for verbatim transcription and audio recordings were transcribed and translated to English by three bilingual Tanzanian team members.

#### Interviews with Family Caregivers

Semi-structured IDIs were completed with 27 family caregivers of pediatric injury patients that were referred from Pausa Health Centre or Hai District Hospital to a higher level of care during the post-intervention phase. We defined a family caregiver as a mother, father, or other relative caring for the child. Other inclusion criteria included fluency in Swahili and need to provide informed consent. The consent form was read aloud by research assistants and then participants were provided a copy. They provided written informed consent or a thumbprint if unable to write prior to completing the qualitative interview. Participants received 10,000 Tanzanian shillings approximately 4 U.S. dollars for their time and transport. The number of participants of 24-30 was preset informed by team based discussions of when thematic saturation was expected to occur.^12^

The IDI guide was developed to determine family caregivers’ view on acceptability and any suggested changes to the intervention. The guide was translated from English to Swahili by three members of our research team that are native speakers, underwent vigorous check for accuracy in translation meetings by a robust team of Swahili speakers, and pilot tested by our team for comprehension and question flow. Interviews were conducted between March 2026 and November 2026. All IDIs were conducted in Swahili by three trained Tanzanian team members with extensive experience and training in qualitative interviewing. All interviewers completed two weeks of vigorous training, including qualitative interviewing strategies and familiarity with the study protocol and qualitative interview guides. IDI were conducted in quiet private locations within the health facilities. Each IDI took approximately 30 minutes. Interviews were audio recorded for verbatim transcription and audio recordings were transcribed and translated to English by three bilingual Tanzanian team members.

### Quantitative Data Analysis

#### Pediatric Injury Registry

To demonstrate a signal of clinical effectiveness, outcomes were compared both pre-intervention and post-intervention. Primary outcome was time to care. Time to care was defined as the median time from care at first health facility to definitive care in hours. Secondary outcome was referral status. Continuous data were represented as means with standard deviation or medians with interquartile ranges. Pearson’s chi squared was used to compare time to care in the pre- and post-P-KIDs CARE implementation phases. All analyses were performed in STATA (version 18.0) and figures drawn using R (version 4.4.1).

#### Surveys

Simple analyses were performed in Excel and R. Mean AIM, IAM, and FIM scores were generated by assigning scores of 1-5 for each response (1=strongly disagree, 2= disagree, 3= neutral, 4=agree, 5=strongly agree), and dividing by four. These were then compiled for all of the healthcare provider participants to calculate a mean and standard deviation AIM, IAM, and FIM for the intervention.

### Qualitative Data Analysis

The IDI guides served as a deductive framework for creating the preliminary codebook. The research team met to reach consensus on the emerging themes and edit the codebook. The codebook was organized around the outcomes of acceptability, appropriateness, and feasibility, as well as any suggested changes to the intervention. The transcripts were coded in Dedoose©. The codebook was continually adapted to reflect new or emerging themes as coding progressed. The coders were all Tanzanian, which provided a cultural insider perspective, and the PI EMK, from the United States, offered a cultural outsider perspective. All transcripts were double coded by two members of the coding team and reviewed by EMK. Intercoder discrepancies were discussed amongst the research team during coding meetings and resolved by consensus, with EMK determining the final code if needed. IDIs were analyzed using Proctor’s implementation outcomes framework to achieve our study goals.

## Results

### Proctor’s Service Outcomes

#### Timeliness

A total of 454 pediatric injury patients were seen at the two health facilities, and 34 patients were referred in the pre-intervention phase from August 2024 to August 2025. A total of 189 patients were seen and 36 were enrolled in the post-intervention phase (Table 1). From August 2024 to August 2025, 34 patients were referred and the time from arrival at first health facility to arrival at definitive care was a mean of 63.10 ± 141.45 hours. From March 2026 to November 2026, 36 patients were referred and the time from arrival at first health facility to definitive care was a mean of 14.35 ± 21.95 hours (Table 2).

**Table 1.** Demographics of pediatric injury patients that were referred in the pre- and post-intervention phases.

| **Demographic** | **N (%)** | **Pre-intervention (N=34)** | **Post-intervention pilot (N=36)** | **P-value (Chi<sup>2</sup>)** |
|---|---|---|---|---|
| **Age group** |  |  |  | **0.044** |
| Infant (0–1 year) | 4 (6.06) | 2 (5.88) | 2 (6.25) |  |
| Toddler (2–3 years) | 17 (25.76) | 7 (20.59) | 10 (31.25) |  |
| Preschool (4–5 years) | 17 (25.76) | 10 (29.41) | 7 (21.88) |  |
| Child (6–11 years) | 13 (19.70) | 9 (26.47) | 4 (12.50) |  |
| Preteen (12–14 years) | 4 (6.06) | 4 (11.76) | 0 (0.00) |  |
| Teen (15–17 years) | 11 (16.67) | 2 (5.88) | 9 (28.12) |  |
| **Sex** |  |  |  | 0.673 |
| Male | 47 (67.14) | 22 (64.71) | 25 (69.44) |  |
| Female | 23 (32.86) | 12 (35.29) | 11 (30.56) |  |
| **Lives with** |  |  |  | 0.339 |
| Single parent | 5 (7.14) | 1 (2.94) | 4 (11.11) |  |
| Both parents | 55 (78.57) | 27 (79.41) | 28 (77.78) |  |
| Grandparent or other | 10 (14.29) | 6 (17.65) | 4 (11.11) |  |
| **Number of children living in the home** |  |  |  | 0.435 |
| 1 (patient) | 14 (20.00) | 5 (14.71) | 9 (25.00) |  |
| 2–3 | 32 (45.71) | 15 (44.12) | 17 (47.22) |  |
| 4–5 | 19 (27.14) | 12 (35.29) | 7 (19.44) |  |
| ≥6 | 5 (7.14) | 2 (5.88) | 3 (8.33) |  |
| **Mechanism of injury** |  |  |  | 0.923 |
| Road traffic injury | 16 (22.9) | 9 (26.5) | 7 (19.4) |  |
| Blunt force/struck/hit | 11 (15.7) | 6 (17.6) | 5 (13.9) |  |
| Fall | 22 (31.4) | 10 (29.4) | 12 (33.3) |  |
| Burn | 18 (25.7) | 8 (23.5) | 10 (27.8) |  |
| Other* | 3 (4.3) | 1 (2.9) | 2 (5.6) |  |
| **Payment method** |  |  |  | 0.520 |
| Personal/family cash | 56 (80.00) | 26 (76.47) | 30 (83.33) |  |
| Insurance | 8 (11.43) | 6 (17.65) | 2 (5.56) |  |
| Hospital exemption | 3 (4.29) | 1 (2.94) | 2 (5.56) |  |
| None and abscond | 3 (4.29) | 1 (2.94) | 2 (5.56) |  |
| **GOS-E Peds** |  |  |  | 0.419 |
| Good outcome (1–2) | 57 (81.43) | 29 (85.29) | 28 (77.78) |  |
| Poor outcome (3–8) | 13 (18.57) | 5 (14.71) | 8 (22.22) |  |

\**Mechanism of Injury Other = Penetrating traumas, drowning, suffocation/choking/hanging, Poisoning/toxic exposure, animal envenomation, child abuse.*

**Table 2.** Time from first care to definitive care.

| **Intervention period** | **N** | **Median (IQR), hours** | **Mean ± SD, hours** | **Range (hours)** | **P-value** |
|---|---|---|---|---|---|
| Pre-intervention | 34 | 6.66 (3.78–62.93) | 63.10 ± 141.45 | 1.17–767.00 | 0.011 |
| Post-intervention | 36 | 3.83 (2.50–11.39) | 15.12 ± 35.29 | 0.92–195.00 |  |

*\*IQR = interquartile range; SD = standard deviation.*

The cumulative probability of reaching definitive care increased more rapidly during the post-intervention period compared with the pre-intervention period, suggesting improved referral timeliness (Figure 2). Approximately 90% of patients reached definitive care within 48 hours in the post-intervention phase, compared with approximately 70% in the pre-intervention. Before the intervention, the monthly median time to definitive care showed substantial variability, with peaks reaching approximately 190 hours. Following the intervention, median times remained consistently below 25 hours, suggesting improved referral timeliness and reduced variability, especially in the very long delays (Figure 3).

**Figure 1.**
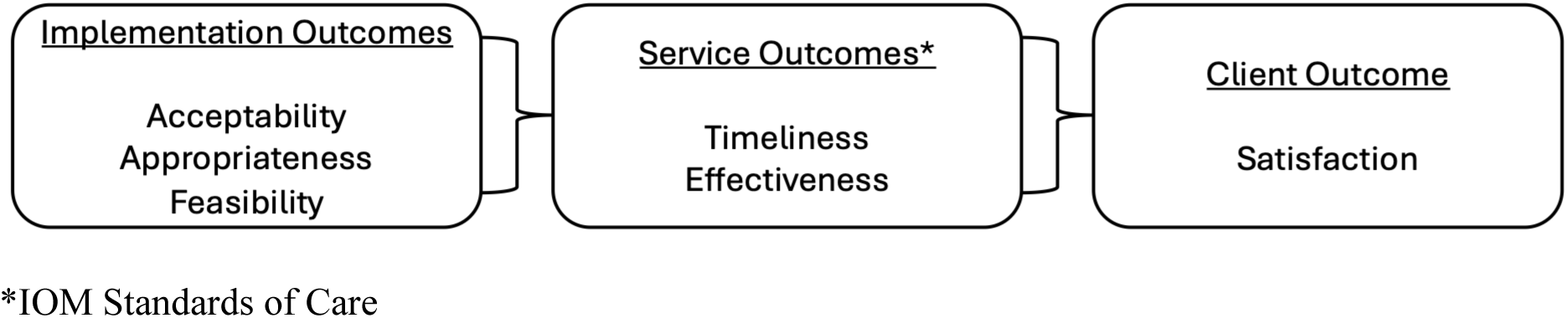
Proctor’s implementation outcomes framework was used to describe outcomes in this study.^9^ *IOM Standards of Care

**Figure 2.**
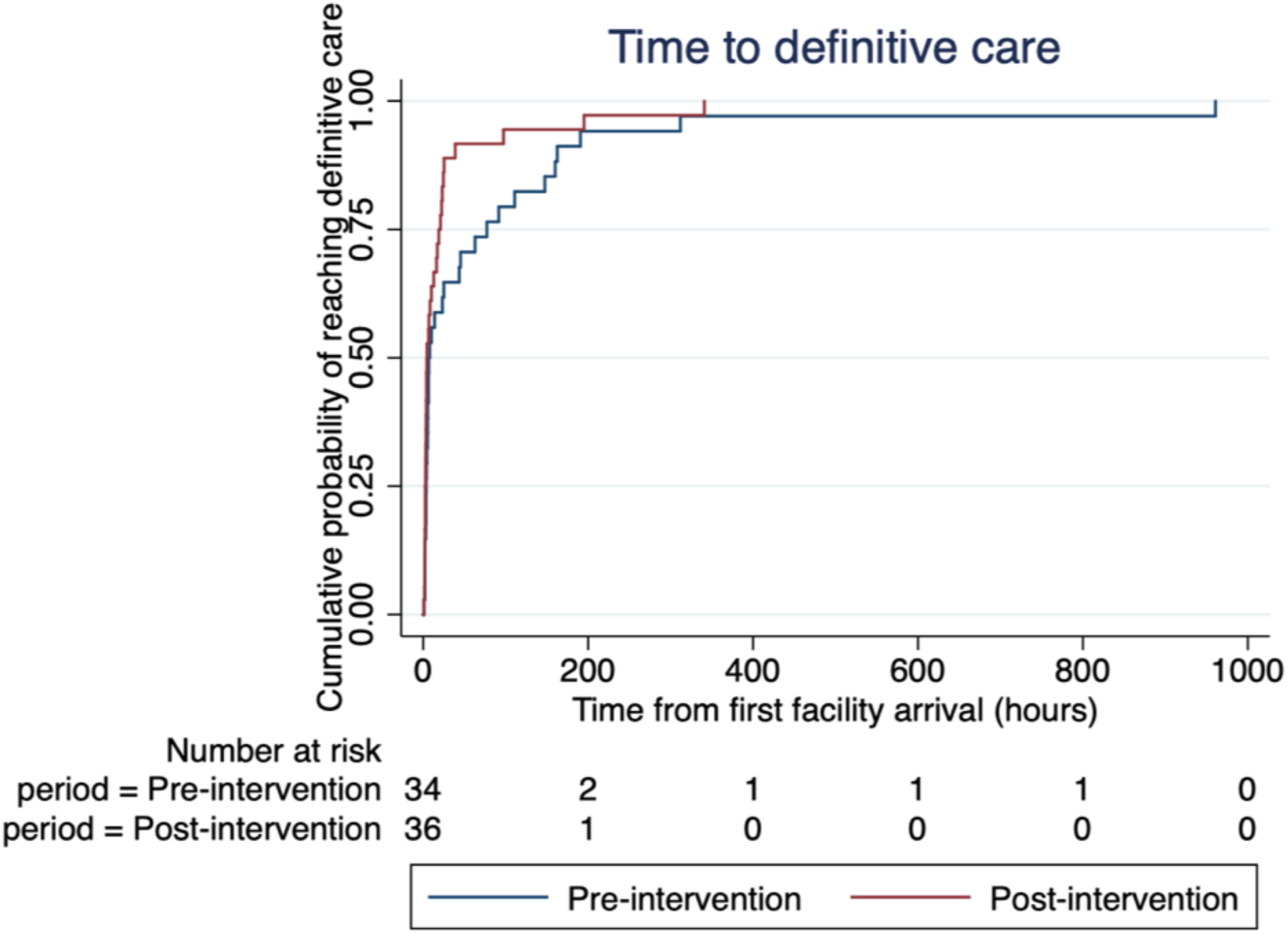
Time to definitive care curves showing cumulative probability of reaching definitive care in the pre-intervention and post-intervention phases *Significance level (log rank test) – 0.07

**Figure 3.**
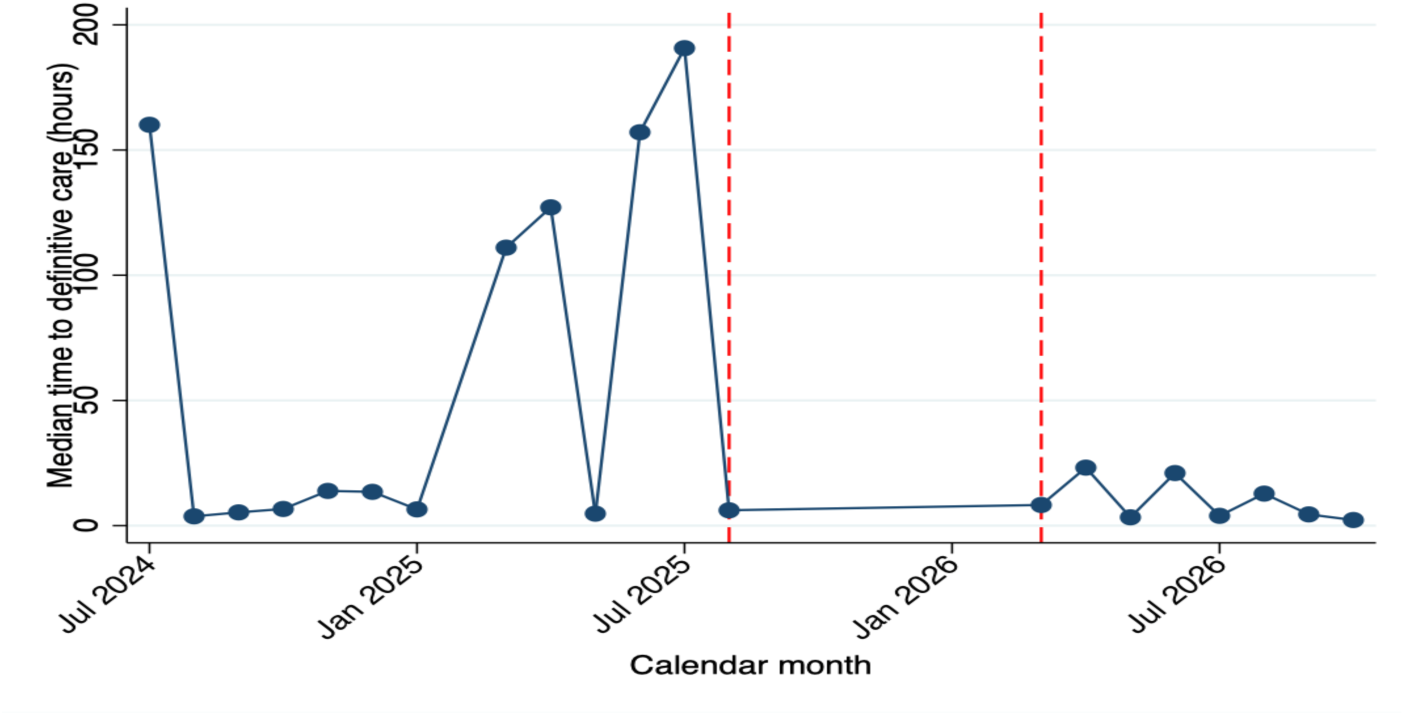
Monthly median time to definitive care (hours) in the pre-intervention and post-intervention phases, demonstrating significant reduction in median times to care especially in the very long delays.

### Effectiveness – signaled by missed referral rate and suboptimal referral rate

During the pre-intervention period, 454 patients were seen at Hai District Hospital and Pasua Health Centre and 34 were referred; 33 on the first presentation to the health facility. Our pre-intervention missed referral rate found by applying our referral decision support tool to the registry was 64.9%; of 94 patients seen who met referral criteria using the referral tool, 61 were not referred on the first visit (64.9%). During the post-intervention period, 186 patients were seen at Hai District Hospital and Pasua Health Centre and 36 were referred on the first presentation to the health facility. When applying the referral decision support tool to our registry data, our post-intervention missed referral rate was 20.0%; of 45 patients seen who met referral criteria, only 9 were not referred (20.0%). The missed referral rate was higher in the pre-intervention group than the post-intervention group (64.9% vs 20.0%, p<0.001).

In addition, among the 33 referred on the first presentation in the pre-intervention period, 8 were referred to locations that did not have the appropriate resources to treat them. Thus, the suboptimal referral rate was 24.2%. Among the 36 referred on the first presentation in the post-intervention period, 4 were referred to the incorrect location on the referral decision support tool. Thus, the suboptimal referral rate was 11.1%. The suboptimal referral rate was not statistically significantly higher in the pre-intervention group than the post-intervention group (24.2% vs 11.1%, p=0.207). When a detailed review of these post-intervention cases was done, it was found that the barrier for these patients was at the healthcare provider level in 2 of the cases, and at the family caregiver level in the other 2 (caregiver refused to follow recommendation of the healthcare provider for referral due to financial barriers).

### Proctor’s Implementation Outcomes

#### Acceptability

In the post-intervention pilot, 34 healthcare providers were enrolled in the surveys. In the in-depth interviews, 27 healthcare providers were enrolled, after which saturation of themes was met. Participants were all doctors, 14 (51.9%) were female, and mean age was 33.1 years.

The mean AIM score was 4.66 (sd=0.34) out of a maximum possible score of 5, indicating that P-KIDs CARE was high acceptable to healthcare providers. During interviews, this was confirmed:

> “Yes, [the tool] met my approval because I wanted to determine whether the child could be managed at our facility or needed to be referred to another hospital. After reviewing the referral decision support tool, it confirmed my assessment and helped me make the decision that the child required referral. The tool supported my clinical judgment and gave me confidence that the referral decision was appropriate.” Healthcare provider at Pasua Health Centre
>
> “The training met my expectations because now I have the confidence to manage children with injuries, including burn injuries. Previously, I had challenges in managing children with burn injuries, but now I have confidence.” Healthcare provider IDI 12 Pasua Health Centre

#### Appropriateness

The mean IAM score was 4.64 (sd=0.35) out of a maximum possible score of 5. This indicates high appropriateness of the intervention to healthcare providers. This was confirmed in qualitative interviews:

> “Yes, it is a very good match because the guidelines are well adapted to our working environment and the resources available at our facility. The recommended treatments and medications, such as pain medications, medicines for reducing abdominal gas and intravenous medications are available and applicable in our setting. The guidelines also consider the equipment and services available around us, making them practical and easy to follow when providing care for pediatric injury patients and helping healthcare providers give timely and appropriate treatment to stabilize the child.” Healthcare provider at Pasua
>
> “The training is applicable at Hai because the facility frequently receives children with various types of pediatric trauma. It provided essential knowledge and skills for the appropriate care of injured children.” Healthcare provider IDI 09 at Hai District Hospital

#### Feasibility

The mean FIM score was 4.69 (sd=0.36) out of a maximum possible score of 5. Thus, P-KIDs CARE was highly feasible to healthcare providers, which was confirmed with qualitative interviews:

> “[It was easy to use] because it provides step-by-step guidance on what to do once you encounter a child with pediatric trauma.” Healthcare provider at Hai District Hospital
>
> “Yes, it was easy to use because the training had already given me a good understanding of different types of injuries and how to manage them. The tool was also clear and user friendly because it provided guidance on each type of injury and the appropriate management. Since these children had sustained burn injuries, I used the burn section of the tool which made it easy to assess their condition and determine the appropriate care.” Healthcare provider IDI 16 at Hai District Hospital

### Proctor’s Client Outcome

#### Family Caregiver Satisfaction

In the post-intervention pilot, 27 family caregivers were enrolled in in-depth interviews. 20 (74.1%) were female, and mean age was 36.1 years. Through qualitative interviews, the majority of the family caregivers were satisfied with the counseling portion of the intervention:

> “Yes, the counseling helped me accept the referral because of the information the doctor provided and the condition I observed in my child. Given the increasing swelling in the doctor’s explanation, I understood that my child needed more specialized care period I believe that taking him to a larger hospital with a necessary diagnostic equipment would give him a better chance of receiving appropriate treatment and recovering.” Family caregiver IDI 23
>
> “The doctor’s explanation helped me understand that the referral was necessary because of the severity of my child’s injuries. I realized that my child needed further evaluation and specialized care at KCMC so I was comfortable proceeding with a referral.” Family caregiver IDI 17

### Suggestions for improvement

Healthcare providers and family caregivers in our study had suggestions to improve all four components of the intervention (Table 3). They also suggested including a financial strategy in the intervention in the future to assist families with paying for some part of their referral or higher level of care.

**Table 3.** Suggested improvements to the P-KIDs CARE intervention by component.

| **P-KIDs CARE Component** | **Suggested theme for improvement** | **Representative Quotes** |
|---|---|---|
| Training of pediatric injury care | Need for ongoing training | “I would recommend continuing the CME sessions to refresh our knowledge and help us gain more experience in managing injured children.” Healthcare provider IDI 22 |
|  |  | “I think the training can be improved by having regular refresher sessions because we do not always encounter injured children and continuous reminders will help everyone maintain the knowledge and skills.” Healthcare provider IDI 02 |
|  | Hands-on training sessions | “For future training sessions, I would recommend including more hands-on practical training, particularly on procedures such as insertion of chest tubes and emergency care of tension pneumothorax.” Healthcare provider IDI 11 |
|  | More time allotted for training | “I would recommend that in the future, adequate time should be allocated for the training, one hour for learning corner it is not enough so we should have a scheduled timetable even for one week to cover each topic separately.” Healthcare provider IDI 15 |
|  |  | “The training was conducted in a single day, and there was a lot of content to cover. I would recommend extending the training to more than one day so that fewer topics can be covered each day, allowing participants enough time to understand the material thoroughly.” Healthcare provider IDI 07 |
| Pediatric injury guidelines | Ensuring tailoring to level of health facility | “Hai District Hospital has more staff and provides a wider range of services compared to health centers. Therefore, its guidelines should be tailored differently to reflect its higher level of care and capacity.” Healthcare provider IDI 09 at Hai District Hospital |
|  | Frequent updates | “I would recommend that the guideline be updated whenever there are new developments in the care of pediatric injured patients. There should be regular revisions and the release of new editions to incorporate the latest updates.” Healthcare provider IDI 10 Hai |
|  | Guideline for polytrauma | “One area that could be improved is the guidance on managing children with multiple trauma. For example, I had a child with a moderate traumatic brain injury (TBI) and a closed femur fracture. If you follow each section of the guideline separately, it recommends referring the child to Mawenzi. However, because the child had multiple injuries, KCMC would have been the more appropriate referral facility. I would recommend adding clearer guidance on referral decisions for children with multiple trauma.” Healthcare provider IDI 07 Hai |
|  | Adding more visual aids | “The guideline could be improved by adding more visual aids such as flowcharts or diagrams to make the steps even easier to follow during emergencies. Including brief case examples or scenarios would also help users better understand how to apply the recommendations in real clinical situations.” Healthcare provider IDI 05 Hai |
|  | Expand referral criteria to include other clinical indications | “I would improve the referral and transfer section by providing more detailed referral criteria. For example, although the guideline recommends referring children with burns above a certain percentage of the total body surface area, I think it should also include other important clinical indications for referrals, such as persistent vomiting, dehydration or other clinical signs concerning. Expanding this section with additional clinical presentation criteria would make the guideline more comprehensive and help healthcare providers make more informed referral decisions.” Healthcare provider IDI 2A Pasua |
| Referral decision support tool | Clearer guidance on fractures | “One suggestion I have is that the guideline currently recommends referral to KCMC only for children with severely displaced fractures. I would recommend adding a section indicating that children with moderately displaced fractures should also be referred to Mawenzi Regional Referral Hospital, as not all fracture cases can be managed at Hai District Hospital.” Healthcare provider IDI 6 Hai |
|  | Clearer guidance on polytrauma | “I would recommend adding clearer guidance on the appropriate referral facility for children with multiple injuries. This information should also be included in the referral decision support tool to help healthcare providers make more appropriate referral decisions.” Healthcare provider IDI 7 Hai District Hospital |
|  | Recommendations on children <5 years of age | “I recommend [all children under five be referred to KCMC] because KCMC has enough pediatric specialists and a larger number of anesthesia providers. Therefore, if surgery is required, it is safer for the child.” Healthcare provider IDI 8 Hai District Hospital |
|  | Expand clinical signs and symptoms | “I would improve the referral decision support tool by expanding the section on clinical signs and symptoms that guide referral decisions as the current information is somewhat limited. More detailed indicators should be included especially for children with burn injuries to help healthcare providers recognize complications early and determine the appropriate level of care. For example, the tool could include more signs of deterioration such as shock, breathing difficulties, reduced consciousness, dehydration or other warning signs that require urgent referral. It would also be helpful to provide clearer guidance on the immediate actions to take and the most appropriate referral destination based on the child’s condition whether to Mawenzi Hospital or KCMC. Adding these details would make the tool more comprehensive, improve clinical decision-making and support timely referral of children who need advanced care.” Healthcare provider IDI 2A Pasua Health Centre |
| Family caregiver counseling template | More detailed explanations on diagnosis, complications, and referral | “I would have appreciated a more detailed explanation of the possible complications the doctor mentioned. I would have liked to understand the specific risks at that time so that I could be better informed about my child's condition and what might happen if the injury was not investigated promptly.” Family caregiver IDI 23 |
|  |  | “I believe the healthcare provider should have provided more detailed information about the referral decision and the reason why my child needed to be transferred to KCMC. When I arrived at Hai hospital, I was advised by medications but after purchasing them, I was later referred to KCMC. I feel like I should have been referred earlier and informed that the available services were not sufficient to manage my child's condition. This would have helped me avoid unnecessary expenses on medications that were not eventually used.” Family caregiver IDI 11 |
|  | Communication training for healthcare providers | “I would recommend strengthening the training on how to communicate with and counsel families when a child requires referral to a higher level facility. Some families are hesitant to seek care at facilities such as mowenzi or KCMC because they are worried about the cost of treatment. Healthcare providers therefore need practical guidance on how to address these concerns, explain the importance of referral and encourage families to seek the care their child needs” Healthcare provider IDI 13 |
| Overall addition to the intervention | Include financial strategy in future | “My main suggestion is that I would appreciate any assistance with the cost of my children's treatment at KCMC.” Family caregiver IDI 16 |
|  |  | “My greatest concern was my financial situation, I had already exhausted all my resources and did not know how I would manage the costs at KCMC. However, the doctor assured me that my child would receive the necessary treatment and advise me not to delay seeking specialized care because of financial worries.” Family caregiver IDI 10 |
|  |  | “I would recommend establishing a better system to support patients who are referred to other hospitals. Sometimes, when I refer a child to Mawenzi Hospital or KCMC the parent tells me that they cannot afford the treatment because of their low income. Therefore, there should be a way to help referred patients access the treatment they need more easily.” Healthcare provider IDI 22 Pasua |
|  |  | “… it would be helpful if patients referred to other facilities could receive some financial support or reduced treatment costs when they arrive as the cost of care can be a challenge for some families.” Healthcare provider IDI 13 Pasua |

## Discussion

This is the first feasibility pilot to prepare for a clinical trial to evaluate a health systems intervention to improve time to care for pediatric injury patients at two first sites of care in Northern Tanzania. While interventions to improve injury triage and care have been studied in high income settings^8,13,14^ and few low-income countries^15^ this is the first study to examine the feasibility of conducting such a trial in Tanzania. We used Proctor’s Implementation Outcomes Framework as a way to synthesize our results. We found a positive trend of P-KIDs CARE being effective at reducing both time to definitive care and reducing the missed referral rate. It is highly acceptable, appropriate, and feasible to healthcare providers, and satisfactory to family caregivers. Our qualitative data suggested improvements that we will incorporate into the intervention. Overall, these findings indicate that a P-KIDs CARE trial could be successfully conducted in the future.

### Effectiveness

Conducting a feasibility study before a definitive trial to evaluate a complex intervention like P-KIDs CARE can inform the design and delivery of the trial.^16^ This pilot study will inform trial design issues, such as recruitment, retention, outcome assessment, uptake of the intervention, and sample size calculation.^17^ This study was done in a relatively short time frame, but provides key insight that will be used to design the next study.^17^ While this study was not powered to determine an effect size, we were able to see a signal of change in the pre-intervention and post-intervention phases with a significantly reduced time from initial care to definitive care in the post-intervention period compared to the pre-intervention period. In addition, there was a decreased missed referral rate in the post-intervention period compared to the pre-intervention period. These findings are encouraging, and signal effectiveness of the intervention. However, we will need to more formally determine effectiveness in a future hybrid type II clinical trial by disseminating P-KIDs CARE across the region.

### Acceptability, Appropriateness, Feasibility, Satisfaction

P-KIDs CARE was found to be highly acceptable, appropriate, and feasible to healthcare providers at two first sites of care in Northern Tanzania. It was also found to be satisfactory to family caregivers. Expected challenges such as limited healthcare provider time to use the intervention and perform the referral did exist but were not found to be significant barriers as healthcare providers reported that it did not add excessive burden to their workflow in interviews. Our healthcare providers also reported that the training was sufficient, and expressed a want for ongoing monthly trainings, which were done during the pilot and will continue to be included in the intervention. Both healthcare providers and family caregivers responded positively to P-KIDs CARE. This supports further regional dissemination in a future hybrid trial, in which implementation outcomes will need to be measured to ensure the intervention is well integrated into the system with high fidelity and sustainability. After efficacy testing, dissemination of the intervention across Northern Tanzania should consider champions on the ground to foster ongoing success.

Our qualitative data suggested improvements to the four components of the intervention. These have been considered and many incorporated to the intervention components during the pilot. One example of this is edits made to the guidelines to make them more relevant to the Northern Tanzanian health system. A study of pediatric traumatic brain injury guidelines showed that the majority of hospitals in LMICs surveyed did not have the resources needed to implement standard pediatric TBI guidelines.^18^ The authors call for the development of guidelines that can be used in LMICs and adapting for the resources available. Another suggestion by both the healthcare providers and family caregivers in our study was to include a financial strategy to alleviate some of the financial burden for families with injured children needing referral. This is supported by studies showing cost as a major burden for these families in our research^5–7,19^ and in other studies in LMICs.^20–22^ Thus, to respond to this, such a financial strategy will be incorporated into our future trial.

## Limitations

This study serves as an initial feasibility study and thus carries limitations within the study design in terms of size, scope, and generalizability. Given that this was a preliminary feasibility study, the sample size was not powered to determine an effect size for outcomes. Thus, the clinical significance of the results should be interpreted cautiously. We will need to do a larger trial to assess the impact on patient outcomes such as morbidity and mortality. In addition, this pilot study was only at two sites, a health center and a district hospital. However, these sites are representative of the region and will inform the future trial. In this pilot, we were able to reach qualitative saturation, which informed our implementation outcomes and will help with trial planning. In addition, there is a survival bias in our study, as those who died prior to arrival to a health center were not included since enrollment was done at the health facilities. We found exceptionally high rates of healthcare provider and family caregiver acceptability and satisfaction with P-KIDs CARE and referral decisions. It is important to note however, that response bias is possible given that the surveys and interviews were conducted by study staff including the study coordinator and research assistants. In an attempt to address this potential bias, all research staff are Tanzanian and spoke with study participants in Swahili, their native language. We also discussed directly about any specific barriers that our study team faced during enrollment.

## Conclusion

In this pilot study, the P-KIDs CARE intervention decreased time to care and the missed referral rate at two first sites of care in Northern Tanzania. It was found to be highly acceptable, appropriate, and feasible to healthcare providers, as well as satisfactory to family caregivers of pediatric injury patients. Our use of a robust co-design approach to develop P-KIDs CARE likely contributed to our favorable outcomes. These promising results support the next stage of this program of research which is to evaluate the clinical, implementation and economic value of the P-KIDs CARE intervention in a hybrid type II clinical trial. Details of the design of this trial will be published separately as a trial protocol paper.

## Author Contributor Statement

Elizabeth M Keating contributed to the paper via the following: conception or design of the work, data collection, data analysis and interpretation, drafting the article, critical revision of the article, and final approval of the version to be submitted.

Rosalia Njau contributed to the paper via the following: data collection, data analysis and interpretation, critical revision of the article, and final approval of the version to be submitted.

Joaquim Magoma contributed to the paper via the following: data interpretation, critical revision of the article, and final approval of the version to be submitted.

Deusdedith Marandu contributed to the paper via the following: data collection, critical revision of the article, and final approval of the version to be submitted.

Emmanual Minja contributed to the paper via the following: conception or design of the work, data interpretation, critical revision of the article, and final approval of the version to be submitted.

Itikija Msuya contributed to the paper via the following: conception or design of the work, data interpretation, critical revision of the article, and final approval of the version to be submitted.

Anord Anthony contributed to the paper via the following: data interpretation, critical revision of the article, and final approval of the version to be submitted.

Francis Sakita contributed to the paper via the following: conception or design of the work, data interpretation, critical revision of the article, and final approval of the version to be submitted.

Getrude Nkini contributed to the paper via the following: data collection, critical revision of the article, and final approval of the version to be submitted.

Nancy Mmary contributed to the paper via the following: data collection, critical revision of the article, and final approval of the version to be submitted.

Irene Mushi contributed to the paper via the following: data analysis and interpretation, critical revision of the article, and final approval of the version to be submitted.

Teresia Mushi contributed to the paper via the following: data analysis and interpretation, critical revision of the article, and final approval of the version to be submitted.

Esther Kiwelu contributed to the paper via the following: data analysis and interpretation, critical revision of the article, and final approval of the version to be submitted.

Suzan Kitomari contributed to the paper via the following: data analysis and interpretation, critical revision of the article, and final approval of the version to be submitted.

Heather T Keenan contributed to the paper via the following: conception or design of the work, data interpretation, critical revision of the article, and final approval of the version to be submitted.

Jennie L Hill contributed to the paper via the following: conception or design of the work, data interpretation, critical revision of the article, and final approval of the version to be submitted.

Melissa H Watt contributed to the paper via the following: conception or design of the work, data interpretation, critical revision of the article, and final approval of the version to be submitted.

Catherine A Staton contributed to the paper via the following: conception or design of the work, data interpretation, critical revision of the article, and final approval of the version to be submitted.

Blandina T Mmbaga contributed to the paper via the following: conception or design of the work, data interpretation, critical revision of the article, and final approval of the version to be submitted.

Joao Ricardo Nickenig Vissoci contributed to the paper via the following: conception or design of the work, data analysis and interpretation, critical revision of the article, and final approval of the version to be submitted.

## Reflexivity Statement

The authors include 13 females and 7 males and span multiple levels of seniority, from research assistants to medical students to full professors in mentorship roles. The authors include 14 members from Tanzania and 6 members from the United States, two very different cultures. All authors have experience conducting research in Northern Tanzania.

## Ethical Approval

This study received ethical approval from the institutional review boards at the Tanzania National Institute for Medical Research (NIMR/HQ/R.8a/Vol.IX/4630; approved 5/21/2024), Kilimanjaro Christian Medical Centre (Research Proposal No. 1450; approved 1/22/2024), and the University of Utah (IRB_00169039; approved 7/27/2023).

## Data Availability Statement

The data underlying this article cannot be shared publicly since the data for this manuscript are covered under a data sharing agreement. For data access requests, please contact our non-author KCMC representative Gwamaka William at.

